# Interpreting executive-task differences in obsessive-compulsive disorder: covariate overlap and measurement in two open datasets

**DOI:** 10.64898/2026.12.14.26370400

**Authors:** Alireza Sedghi, Hojjatollah Farahani

## Abstract

Can adults with obsessive-compulsive disorder (OCD) perform more poorly than controls on average across several cognitive tasks even when the evidence for each task is uncertain? We examined this question in an exploratory reanalysis of two public datasets. In the first cohort, 29 adults with OCD and 29 controls completed tests of spatial working memory, set shifting, and response inhibition. We also examined 26 adults with body dysmorphic disorder. We put error counts and stop-signal reaction times on a common scale and gave each task equal weight. Across five models, we examined how the choice of adjustment affected the comparison. After adjustment for age, sex, and reading score, the OCD group performed more poorly by an average of 0.47 standard deviations (95% confidence interval 0.11 to 0.84, n = 57). Each task-specific interval in this model included zero. The average ranged from 0.45 to 0.52 when we omitted one task at a time. Among the same 56 participants, adding depressive symptoms changed the estimate from 0.46 to 0.26. Three of 28 participants with OCD had depression scores within the control range. Set-shifting errors clustered among participants who did not pass the rule-change stage. In the second cohort, estimates for both shared tasks pointed in the same direction. Reporting task scores alongside their average shows how the comparison group and the scoring rules shape the interpretation of cognitive differences in OCD.

**Graphical overview:** 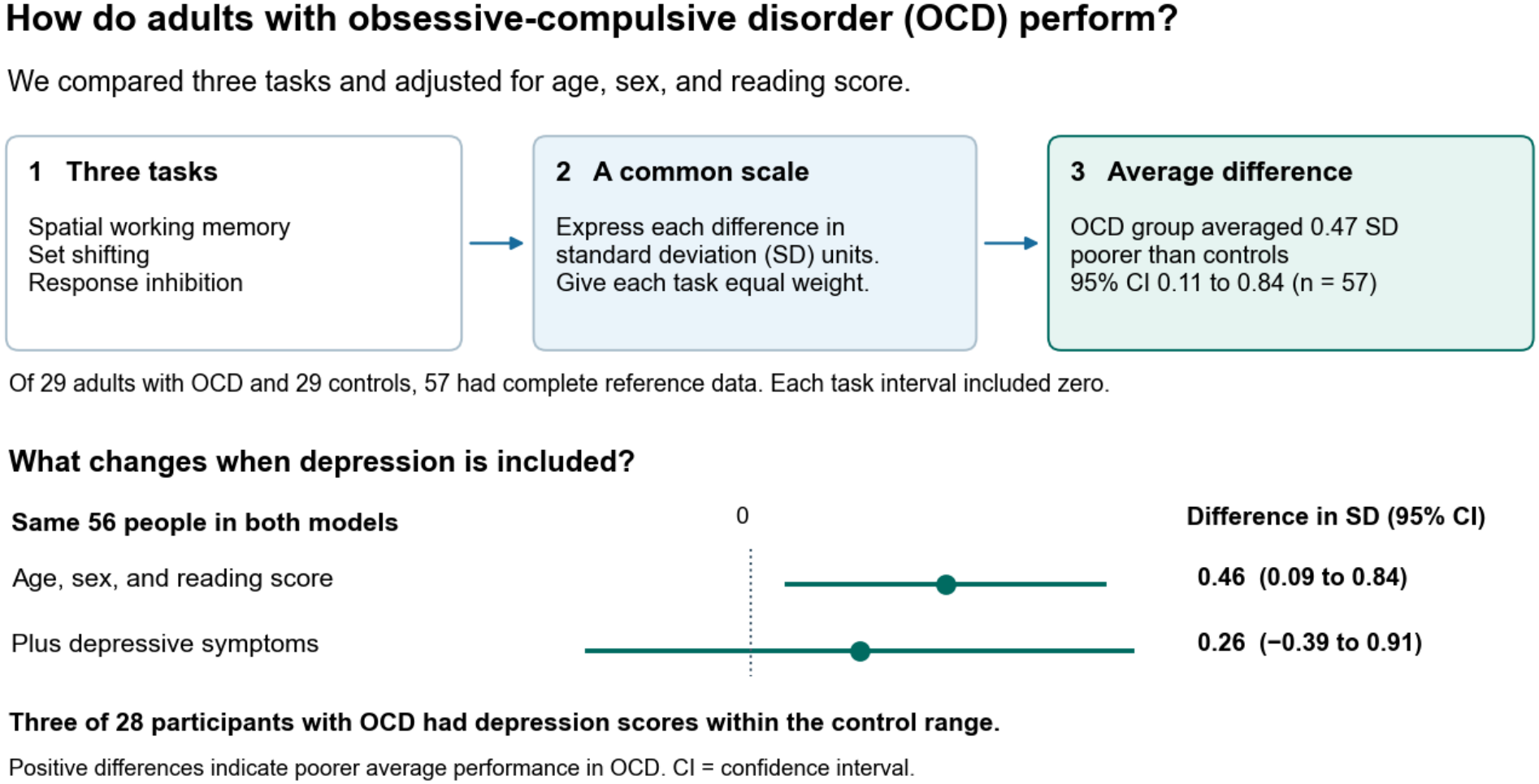

What changes when the model includes depressive symptoms? In Cohort 1, adults with obsessive-compulsive disorder (OCD) performed more poorly than controls by an average of 0.47 standard deviations (SD) across three equally weighted tasks (spatial working memory, set shifting, and response inhibition) after adjustment for age, sex, and reading score (57 people). To isolate the change in adjustment, the lower panel compares two models fitted to the same 56 people who also had depression scores. Points mark the average difference, horizontal lines show 95% confidence intervals (CI), and the dotted line marks zero. Reading from the first row to the second, the estimate falls from 0.46 SD (95% CI 0.09 to 0.84) to 0.26 SD (95% CI −0.39 to 0.91). The second interval is wider and includes zero. Only 3 of 28 participants with OCD scored within the control range for depression.

## Introduction

A psychologist reading a study of obsessive-compulsive disorder (OCD) might ask two questions. Do patients perform more poorly than controls across a set of cognitive tasks? Is there evidence of poorer performance on each task? The distinction matters when a patient group makes more errors on several tests but each estimate has a wide confidence interval. A summary across tasks can reveal a pattern that is hard to see in any one comparison. For a psychologist interested in a particular ability, such as stopping a response, the result for that task still matters.

Meta-analyses have found small to moderate group differences in working memory, shifting attention, and stopping actions (Abramovitch et al., 2013; Shin et al., 2014; Snyder et al., 2015). For example, Snyder and colleagues reported standardized differences of 0.47 for visuospatial working memory, 0.50 for intra-extra dimensional shifting, and 0.62 for stop-signal reaction time (SSRT) (Snyder et al., 2015). A synthesis of 112 studies identified a gap between the evidence for group differences and what is known about their consequences for patients (Clarke et al., 2024). In a treatment study of OCD and anorexia nervosa, the investigators found no evidence that the measures of cognitive flexibility predicted or mediated treatment outcomes (van Passel et al., 2025). Meanwhile, a 2026 ENIGMA-OCD analysis of 475 people with OCD and 345 controls found differences in brain activation during executive tasks (Džinalija et al., 2026). Interpreting this growing body of work requires a clear account of what the behavioral scores measure and which groups the studies compare.

Individual studies illustrate why the question persists. Using the Cambridge Neuropsychological Test Automated Battery (CANTAB), Ren and colleagues found no statistically significant differences across five tasks in 46 adults with OCD and 45 controls (Ren et al., 2021). Chen and colleagues reported a similar conclusion in a comparison of 29 adults with OCD, 26 with body dysmorphic disorder (BDD), and controls (Chen et al., 2023). Their public dataset (Chen, 2018) gives us a way to ask how large a difference is compatible with those observations. To conclude that two groups perform similarly, researchers need to specify how small a difference would be unimportant and estimate the difference precisely enough to rule out larger values (Lakens, 2017).

The comparison itself can change when researchers adjust for depressive symptoms, as in the analysis by Chen and colleagues (Chen et al., 2021; Chen et al., 2023). An unadjusted comparison describes the two groups as recruited. A model that includes depression asks how their scores differ at the same modeled level of depressive symptoms. If most patients score above the highest value among controls, the model has to estimate how controls would perform at symptom levels rarely or never observed in that group (Miller & Chapman, 2001; Westreich & Cole, 2010). Comparing depression averages across studies (Clarke et al., 2024) and comparing people with similar symptoms within a study address different questions.

Task scoring adds another layer to the comparison. Consider a participant who repeatedly applies an old rule after the correct rule changes. In the set-shifting task, those errors contribute to the total for that stage and help determine whether the participant advances. Reporting the error count alongside the number who advanced gives the reader a fuller picture. In the stop-signal task, researchers estimate the time needed to interrupt an action from reaction times and the timing of the stop signal (Verbruggen et al., 2019). Here, interpreting a difference in milliseconds begins with understanding how the summary was calculated.

We asked how large the average OCD–control difference was across three executive tasks and how the evidence for that average compared with the evidence for poorer performance on every task. We then held the participants constant while changing the adjustment for depression, examined the scores that the groups had in common, and examined how the scoring rules affected the interpretation of the task differences. A second public dataset (Biria et al., 2025) allowed us to examine working memory and set shifting in a sample with a different distribution of symptoms. Linking these comparisons within the same records makes it possible to distinguish changes in the sample from changes in the question a model addresses. The graphical abstract summarizes the first cohort’s results.

## Materials and methods

### Design

We reanalyzed participant records from two cross-sectional studies (S5 Fig). We chose the questions, models, and sensitivity analyses after seeing the data and the published results. This retrospective analysis was exploratory and unregistered. We use one reference model throughout to make comparisons across analyses easier to follow. We followed the Strengthening the Reporting of Observational Studies in Epidemiology (STROBE) guidelines (von Elm et al., 2007) (S1 Checklist).

### Data sources and participants

#### Cohort 1

Chen and colleagues recruited patients with OCD from two specialist psychiatric outpatient clinics in Stockholm, patients with BDD from two studies of internet-delivered cognitive behavioral therapy, and controls through an online advertisement (Chen, 2018; Chen et al., 2021; Chen et al., 2023). We used the preprint (Chen et al., 2021) for the eligibility criteria and original model specifications. Patients had a primary diagnosis of OCD or BDD under the fifth edition of the Diagnostic and Statistical Manual of Mental Disorders. Exclusion criteria included a recent change in psychotropic medication, completion of cognitive behavioral therapy for either disorder in the preceding 12 months, or current psychological treatment. The investigators also excluded patients with both disorders, current substance abuse or dependence, bipolar disorder, a psychotic disorder, acute suicidal ideation, or a severe personality disorder. The investigators excluded controls who had a current or past psychiatric disorder, took psychotropic medication, or had a chronic somatic disease. Diagnostic interviews included the Mini International Neuropsychiatric Interview and the Structured Clinical Interview (SCID).

We downloaded the Cohort 1 file from Mendeley Data on 25 November 2026. Its 84 records include 29 labeled OCD, 26 labeled BDD, and 29 controls. The journal article reports 28 controls (Chen et al., 2023). We kept all 29 control records and repeated the comparison after omitting each in turn. The file coded sex as 0 or 1 without a key. We provisionally interpreted 1 as female because the counts for that code (19 controls, 15 OCD, 18 BDD) matched the numbers of women in the preprint (Chen et al., 2021). The analysis repository (Flygare, 2020) contained no files when last accessed on 25 November 2026.

On 25 November 2026, we asked the source authors to clarify the control count, sex coding, and go-trial reaction time variable.

#### Cohort 2

The file accompanying the study by Biria and colleagues (Biria et al., 2025; Biria, *n*.d.) contains working-memory and set-shifting data for 32 participants with OCD and 30 healthy volunteers. We downloaded the cited GitHub version on 25 November 2026. Each of the 98 participants in the full file has four rows labeled 1–4. We analyzed one record per person. Within the two groups of interest, task scores, age, sex, and group agreed across each person’s rows. Verbal IQ varied across rows for two people and the depression rating varied for one. We took the median of the available numeric values and retained the first consistent, nonmissing label for sex and group. We checked the results using the first row, the last row, and a rule excluding people with conflicting records (S13 Table and S16 Table). Working-memory scores were available for 31 participants with OCD and 28 volunteers. The corresponding counts for set shifting were 31 and 29.

The investigators confirmed primary OCD using the fourth edition of the Diagnostic and Statistical Manual of Mental Disorders (Biria et al., 2025). Participants with OCD had no other Axis I disorder. They scored above 7 on the Yale-Brown Obsessive Compulsive Scale and above 42 on the Obsessive-Compulsive Inventory. Screening for healthy volunteers included the Mini International Neuropsychiatric Interview and excluded anyone with a current or past psychiatric disorder. Excessive drug or alcohol use, a neurological deficit, or a head injury excluded participants from either group.

#### Measures

From the six principal outcomes in the preprint by Chen and colleagues (Chen et al., 2021), we chose one for each of the three tasks. These measures correspond to earlier task-level estimates (Snyder et al., 2015). We gave the tasks equal weight when computing the average. Higher values indicate poorer performance on all three measures.

In Spatial Working Memory (SWM), participants search boxes for hidden tokens (Cambridge Cognition, *n*.d.-b). Returning to a box where a token has already been found counts as a between-search error. We compared the number of these errors.

In the Intra-Extra Dimensional Set Shift (IED) task, feedback helps participants learn which stimulus to choose (Cambridge Cognition, *n*.d.-a). At stage 8 of 9, the correct choice depends on a feature that was previously irrelevant (Chen et al., 2021). We counted errors at this extra-dimensional shift. Participants advance after six consecutive correct responses. The task ends if they fail to meet that criterion within 50 trials, as described in the supplementary task protocol (Vaghi et al., 2017). A record of seven completed stages identifies a participant who did not pass stage 8. The file also distinguishes those who finished eight stages from those who finished all nine.

In the Stop Signal Task, participants respond quickly to a go signal and try to cancel their response when a stop signal follows (Cambridge Cognition, *n*.d.-c). SSRT estimates how long it takes to stop a response already under way. We used the value supplied for the last half of the task, which we call released SSRT.

The other three principal outcomes in the original study (Chen et al., 2021) describe search strategy, total IED errors (including those at stage 8), and go-trial response speed. We examined them separately, along with the number of unfinished IED stages, calculated by subtracting the number completed from nine.

The file gives one SSRT, one stop-signal delay, and one go-trial reaction time per person. We examined how these three values related to each other. Consensus guidance recommends the integration method and advises against estimating SSRT when the probability of responding on stop trials falls outside 0.25 to 0.75 (Verbruggen et al., 2019).

Clinicians rated symptom severity with the 10-item Yale-Brown Obsessive Compulsive Scale (Y-BOCS) for OCD (Goodman et al., 1989) and its 12-item BDD adaptation (BDD-YBOCS) for BDD (Phillips et al., 1997). Each Y-BOCS item ranges from 0 to 4, for a total of 0 to 40. Cohort 1 participants rated depressive symptoms on the self-rated Montgomery–Åsberg Depression Rating Scale (MADRS-S) (Svanborg & Åsberg, 1994). The Swedish National Adult Reading Test (NART-SWE) provided an estimate of premorbid ability (Rolstad et al., 2008). The file records selective serotonin reuptake inhibitor (SSRI) use for patients. For Cohort 2, we used the recorded Montgomery–Åsberg Depression Rating Scale (MADRS) score and the verbal IQ estimate based on the National Adult Reading Test (Biria et al., 2025).

### Statistical analysis

#### Comparing performance across tasks

Our first question concerned the size of the average group difference (S4 Fig). Errors and milliseconds have different units, so we divided each outcome by the pooled within-group standard deviation (*SD*) for participants with OCD and controls. We subtracted the control estimate from the OCD estimate for each task. A positive value means poorer performance in the OCD group. We then averaged the three differences, giving each task one-third of the weight. This calculation summarizes differences between groups. We report the three separate estimates alongside it.

The main comparison drew on 29 participants with OCD and 29 controls. The number in each model depended on which covariates were available. This kept the scale and the relationships between covariates and outcomes specific to the two groups being compared. We examined the contribution of the BDD group in a separate analysis.

To show the size of the difference in familiar units, we first compared group means in errors or milliseconds. We also report Hedges’ *g*, a standardized difference corrected for small samples, with a large-sample 95% confidence interval (CI) (Hedges & Olkin, 1985). We resampled participants within each group to obtain a bias-corrected and accelerated bootstrap interval (Efron & Tibshirani, 1993). A two-sided permutation test used the Welch *t* statistic. For Cohort 1 we adjusted the three task *p* values within each group comparison using the Benjamini–Hochberg procedure (Benjamini & Hochberg, 1995). S1 Appendix describes the Holm adjustment (Holm, 1979).

We next asked how the estimates changed when we compared people of similar ages and accounted for sex and reading scores. We used ordinary least squares with heteroskedasticity-consistent (HC3) standard errors and a *t* reference distribution (Long & Ervin, 2000). With our scaling, the unadjusted coefficient equals Cohen’s d. We fitted five models. The first used group alone. The second added age and sex. Our reference model added NART-SWE to account for differences in estimated premorbid ability. The fourth included age and NART-SWE. The fifth added MADRS-S to the reference model. Each model used participants with complete data for its covariates.

To assess how much direct evidence supported a comparison at similar levels of depressive symptoms, we plotted the MADRS-S scores for each group and counted how many people fell within the shared range (Miller & Chapman, 2001; Westreich & Cole, 2010). We also calculated variance inflation factors to measure how closely group membership tracked the other predictors. Because the source study excluded controls who took psychotropic medication (Chen et al., 2021), we describe SSRI use within the patient groups.

#### What the three tasks tell us together

The same people completed all three tasks. We fitted the outcomes together so that each had its own group difference and covariate slopes. We used participant-clustered standard errors (CR1) to account for the relationship among a person’s scores (Cameron & Miller, 2015; Pustejovsky & Tipton, 2018). We tested whether the average difference was zero, whether all three differences were jointly zero, and whether the differences were equal across tasks. We checked these tests with a restricted wild-cluster bootstrap using 9,999 replications.

The question of poorer performance on every task requires evidence for each one. We therefore took the largest of the three one-sided *p* values, an intersection-union test (Berger, 1982). We report this test with both task-specific HC3 and clustered CR1 standard errors. S1 Appendix gives the formulas and resampling procedures.

#### Sensitivity analyses

We examined whether any single control record or task accounted for the average by leaving out one record or one task at a time. We also fitted a model that included BDD and scaled each outcome using the *SD* across all 84 records. To study missing covariates, we used all 84 records in Cohort 1 to generate 50 completed datasets by iterative Bayesian-ridge posterior sampling. The imputation model included group, all three task outcomes, and the covariates. We pooled estimates using Rubin’s rules with Barnard–Rubin degrees of freedom (Barnard & Rubin, 1999; Rubin, 1987; Sterne et al., 2009; van Buuren, 2018), retaining the covariance among tasks in each dataset (S16 Table). This assumes the measured variables account for the pattern of missing values. Finally, we modeled SWM and IED error counts directly, using negative-binomial models with a log link and HC0 standard errors. The resulting ratios compare the expected numbers of errors in the two groups.

#### Additional descriptive analyses

To put the group differences in context, we compared BDD with controls and OCD with BDD. We also compared each SSRI subgroup with controls and calculated Spearman correlations between task performance and symptom severity. We adjusted the four additional task comparisons within each contrast using the Benjamini–Hochberg procedure. For the IED task we described stage completion and counted errors among those who passed stage 8. For the stop-signal task we compared the recorded go-trial reaction time with the sum of SSRT and delay. A post hoc analysis examined how much observations with delays below 50 ms influenced the result.

#### Comparison with Cohort 2 and checks on precision

For the two tasks shared by the cohorts, we compared the unadjusted estimates side by side. In Cohort 2 we then adjusted for age, sex, and verbal IQ before adding MADRS. We examined the overlap of depression scores separately for each scale. S11 Table gives a descriptive fixed-effect estimate, as two studies provide little information about variation between studies (Friede et al., 2017). To show the precision available at these sample sizes, we calculated the difference detectable with 80% power in an unadjusted two-sided test at the 0.05 level and the power to detect a difference of 0.50 *SD*.

We added four checks after examining the initial results (S15 Table). We resampled participants within groups 10,000 times for each model, recalculating the pooled SDs to include uncertainty in the scale itself. We used the same resamples to estimate the averages for each pair of tasks. We also compared models with and without MADRS-S in exactly the same people and calculated the shared ranges for age, NART-SWE, and MADRS-S separately. To illustrate precision, we compared the 90% CI for the reference average with two example ranges, ±0.30 and ±0.50 *SD* (Lakens, 2017). We chose these ranges after inspecting the data.

We reran the original analyses in Python 3.12.8 with fixed package versions. The supplementary analyses used seed 20261205. The additional imputation checks retained seed 20261125. S1 Appendix explains the procedures, and S1 File includes the analysis code, software requirements, aggregate results, and numerical comparisons from the rerun.

#### Ethics statement

We analyzed de-identified public records and had no contact with participants. We collected no new data and made no attempt to identify anyone. The Cohort 1 preprint reports written consent and approval from the Regional Ethical Review Board in Stockholm (2015/1088-32 and 2013/1773-31/4) (Chen et al., 2021). For the groups used here, the Cohort 2 investigators reported written informed consent and approval from the East of England – Cambridge South Research Ethics Committee (16/EE/0465) (Biria et al., 2025). These approvals cover the original studies. We did not seek a new approval or waiver for this secondary analysis.

## Results

### Participants

All 84 Cohort 1 records contained the three task scores (Table 1). Reading scores were missing for one control and two participants with BDD. One of these two also lacked age and sex data. One participant with OCD lacked a MADRS-S score. Of the 29 participants with OCD, 23 took an SSRI, as did 5 of the 26 participants with BDD.

**Table 1.** Participant characteristics by cohort and diagnostic group.

|  | **Cohort 1** |  |  | **Cohort 2** |  |
| Characteristic | Controls | OCD | BDD | Healthy volunteers | OCD |
|---|---|---|---|---|---|
| Participants, n | 29 | 29 | 26 | 30 | 32 |
| Age, years | 30.79 (11.91) | 31.17 (9.16) | 30.72 (9.51) [*n* = 25] | 40.37 (12.37) | 35.78 (13.15) |
| Female, *n*/*N* (%) | 19/29 (65.5%) | 15/29 (51.7%) | 18/25 (72.0%) | 16/30 (53.3%) | 19/32 (59.4%) |
| NART-SWE score | 37.93 (5.00) [*n* = 28] | 33.41 (5.85) | 37.71 (5.85) [*n* = 24] | — | — |
| Verbal IQ estimate | — | — | — | 116.35 (6.10) | 116.96 (4.69) [*n* = 30] |
| Depression score | 2.79 (2.58) | 21.46 (8.80) [*n* = 28] | 17.12 (8.04) | 2.33 (3.97) | 9.44 (7.99) |
| Depression score, range | 0 to 9 | 4 to 34 | 4 to 35 | 0 to 17 | 0 to 28 |
| Symptom severity | — | 24.86 (5.19) | 29.38 (5.35) | — | 21.31 (5.52) |
| Taking an SSRI, *n*/*N* | not recorded | 23/29 | 5/26 | not analyzed | not analyzed |

Note. Values are means (*SD*) unless indicated. Brackets give the number of participants with available data. Cohort 1 used the self-rated Montgomery–Åsberg Depression Rating Scale (MADRS-S). Cohort 2 used the MADRS. We describe these scores separately because the two measures differ. Symptom scores come from the Yale-Brown Obsessive Compulsive Scale (Y-BOCS) for obsessive-compulsive disorder (OCD) and its BDD adaptation (BDD-YBOCS) for body dysmorphic disorder (BDD). For Cohort 1 we inferred the meaning of the 0/1 sex code from published counts and included all 29 control records (28 in the original article). A dash marks an unmeasured variable. NART-SWE denotes the Swedish National Adult Reading Test, SSRI a selective serotonin reuptake inhibitor, and *SD* the standard deviation.

Depression scores overlapped little between participants with OCD and controls (Figure 1 and S1 Table). MADRS-S scores ranged from 4 to 34 in OCD and from 0 to 9 in controls. The means were 21.46 (*SD* 8.80) and 2.79 (*SD* 2.58), respectively. The shared range of 4 to 9 included 3 of 28 participants with OCD and 8 of 29 controls.

**Figure 1.**
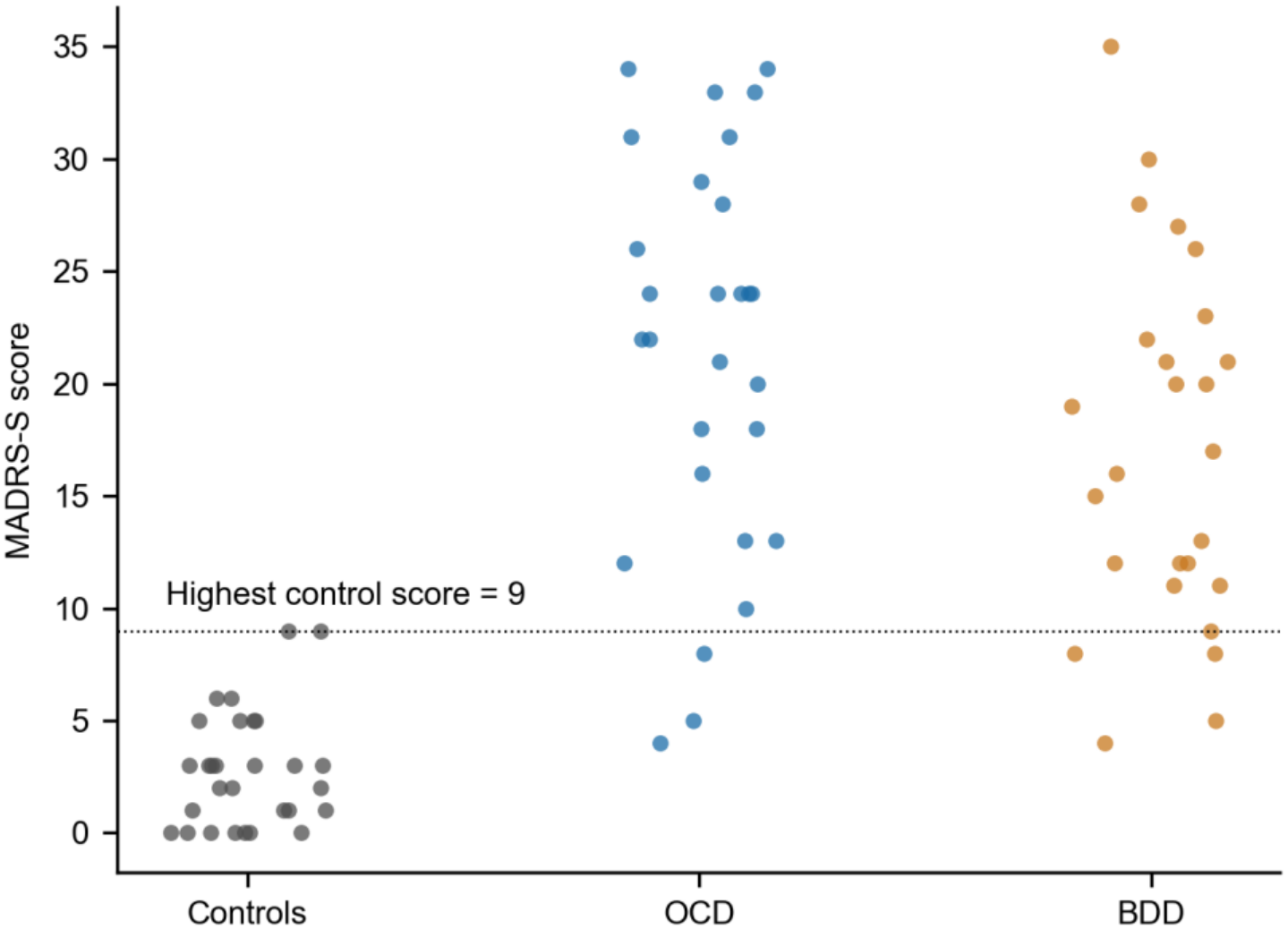
How much did depression scores overlap in Cohort 1? Each dot represents one person with a recorded score. Gray indicates controls (*n* = 29), blue obsessive-compulsive disorder (OCD, *n* = 28), and orange body dysmorphic disorder (BDD, *n* = 26). Higher scores on the self-rated Montgomery–Åsberg Depression Rating Scale (MADRS-S) indicate more severe symptoms. Horizontal spacing within groups separates dots for readability. The dotted line marks the highest control score (9). Only three of the 28 participants with OCD scored within the control range. The groups therefore offered few direct comparisons at similar levels of depressive symptoms.

The mean NART-SWE score was 33.41 (*SD* 5.85) in OCD and 37.93 (*SD* 5.00) in controls, a difference of about −0.8 *SD*. Despite this difference, reading scores overlapped substantially. Scores ranged from 23 to 43 in OCD and from 24 to 47 in controls. The shared range of 24 to 43 included 28 of 29 participants with OCD and 25 of 28 controls with a recorded score (S16 Table).

### Average performance and individual task results

Before adjustment, the 29 participants with OCD made an average of 10.0 more SWM errors than the 29 controls (*g* = 0.61, 95% CI 0.09 to 1.13). They made 3.1 more IED errors (*g* = 0.30, 95% CI −0.21 to 0.81), and their released SSRT was 26.6 ms longer (*g* = 0.59, 95% CI 0.07 to 1.11). The corresponding *q* values were 0.037, 0.263, and 0.037 (Table 2 and S1 Fig).

**Table 2.** Unadjusted differences in task performance between groups.

| **Endpoint** | ***n*** | **First group mean (SD)** | **Second group mean (SD)** | **Mean gap** | ***g (95% CI)*** | **BCa 95% CI** | ***p*** | ***q*** |
|---|---|---|---|---|---|---|---|---|
| **Cohort 1. OCD vs controls** |  |  |  |  |  |  |  |  |
| SWM between-search errors | 29/29 | 24.3 (19.1) | 14.3 (12.3) | 10.0 | 0.61 (0.09 to 1.13) | 0.11 to 1.08 | 0.022 | 0.037 |
| IED extra-dimensional errors | 29/29 | 11.3 (11.2) | 8.2 (9.3) | 3.1 | 0.30 (−0.21 to 0.81) | −0.22 to 0.81 | 0.263 | 0.263 |
| Released SSRT, ms | 29/29 | 198.4 (51.1) | 171.8 (37.0) | 26.6 | 0.59 (0.07 to 1.11) | 0.10 to 1.02 | 0.024 | 0.037 |
| **Cohort 1. BDD vs controls (descriptive)** |  |  |  |  |  |  |  |  |
| SWM between-search errors | 26/29 | 21.3 (16.2) | 14.3 (12.3) | 7.0 | 0.48 (−0.05 to 1.01) | −0.06 to 1.03 | 0.078 | 0.235 |
| IED extra-dimensional errors | 26/29 | 11.0 (10.7) | 8.2 (9.3) | 2.8 | 0.27 (−0.25 to 0.80) | −0.26 to 0.83 | 0.310 | 0.313 |
| Released SSRT, ms | 26/29 | 182.0 (37.2) | 171.8 (37.0) | 10.2 | 0.27 (−0.25 to 0.79) | −0.27 to 0.79 | 0.313 | 0.313 |
| **Cohort 1. OCD vs BDD (descriptive)** |  |  |  |  |  |  |  |  |
| SWM between-search errors | 29/26 | 24.3 (19.1) | 21.3 (16.2) | 3.0 | 0.17 (−0.36 to 0.69) | −0.36 to 0.68 | 0.531 | 0.796 |
| IED extra-dimensional errors | 29/26 | 11.3 (11.2) | 11.0 (10.7) | 0.3 | 0.03 (−0.49 to 0.55) | −0.49 to 0.56 | 0.915 | 0.915 |
| Released SSRT, ms | 29/26 | 198.4 (51.1) | 182.0 (37.2) | 16.4 | 0.36 (−0.17 to 0.88) | −0.17 to 0.82 | 0.180 | 0.539 |
| **Cohort 2. OCD vs healthy volunteers** |  |  |  |  |  |  |  |  |
| SWM between-search errors | 31/28 | 9.6 (9.5) | 7.5 (8.9) | 2.1 | 0.23 (−0.28 to 0.73) | −0.31 to 0.73 | 0.380 | — |
| IED extra-dimensional errors | 31/29 | 9.1 (9.6) | 6.2 (7.1) | 2.9 | 0.33 (−0.17 to 0.84) | −0.21 to 0.79 | 0.192 | — |

Note. Within each comparison, *n* and the two means follow the group order in the heading. The mean gap is the first mean minus the second. Positive values indicate more errors or a longer stopping time in the first group. We calculated differences and Hedges’ *g* before rounding. BCa denotes a bias-corrected and accelerated bootstrap confidence interval (CI) from 10,000 resamples. The two-sided permutation *p* values use the Welch *t* statistic and 100,000 reallocations. The *q* values adjust for the three tasks within each comparison by the Benjamini–Hochberg method. A dash indicates that this adjustment was omitted in Cohort 2. OCD denotes obsessive-compulsive disorder, BDD body dysmorphic disorder, SWM Spatial Working Memory, IED Intra-Extra Dimensional Set Shift, SSRT stop-signal reaction time, and *SD* standard deviation.

After adjustment for age, sex, and reading score, the OCD group performed more poorly by an average of 0.47 *SD* across the three tasks (95% CI 0.11 to 0.84, *n* = 57, exploratory *p* = 0.013, wild-cluster bootstrap *p* = 0.016). All three estimates pointed in the same direction. The differences were 0.53 *SD* for SWM (95% CI −0.05 to 1.11), 0.38 for IED (−0.25 to 1.01), and 0.51 for released SSRT (−0.02 to 1.05). Each of these intervals included zero (Table 3 and Figure 2).

**Figure 2.**
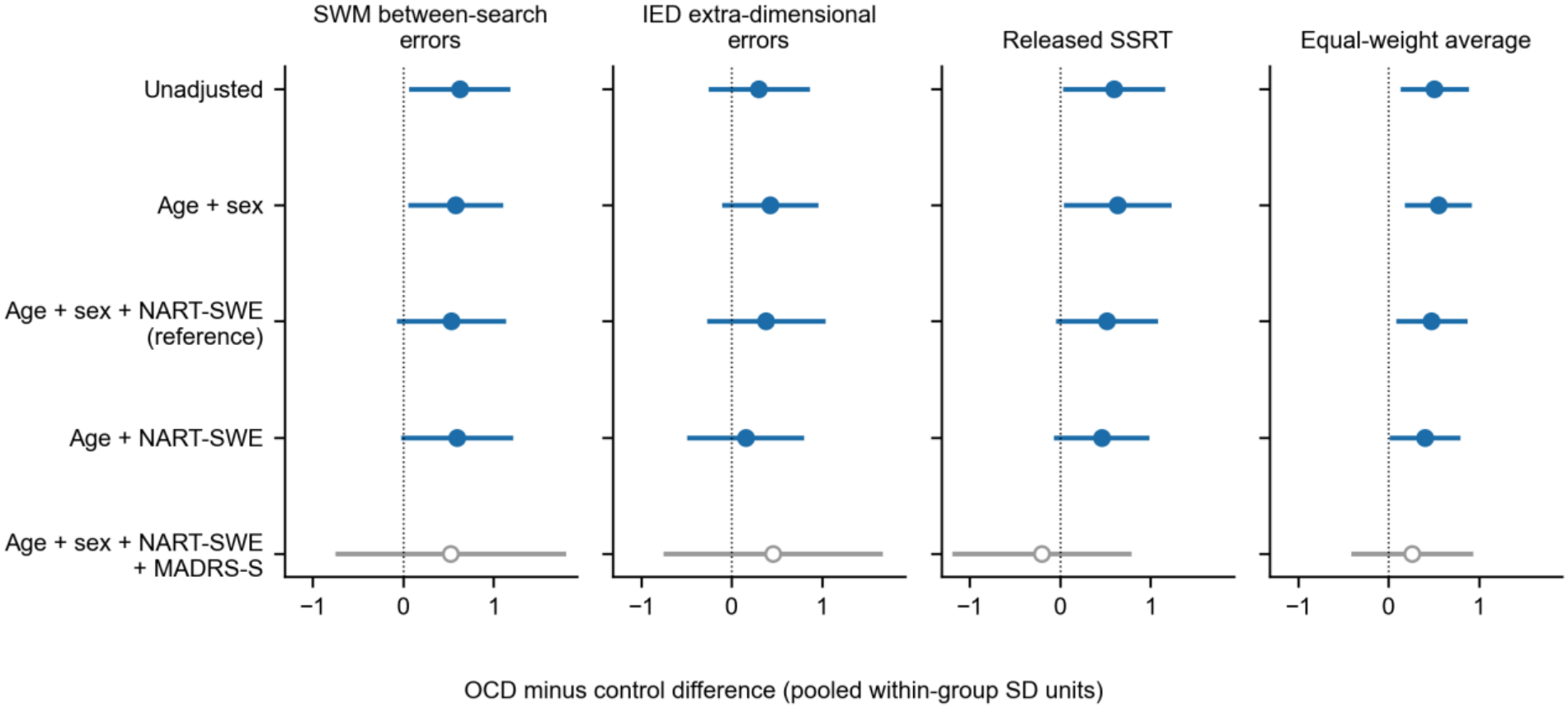
How did adjustment change the estimated differences in performance? In Cohort 1, each row compares the groups with the same adjustment across four panels. The first three panels show spatial working memory (SWM) errors, errors at the extra-dimensional stage of the Intra-Extra Dimensional Set Shift (IED), and released stop-signal reaction time (SSRT). The fourth averages the three differences with equal weight. Each point gives the estimated mean for obsessive-compulsive disorder (OCD) minus the estimated control mean in pooled within-group standard deviation (*SD*) units. Positive values indicate poorer performance in OCD. Horizontal lines are 95% confidence intervals. The vertical dotted line marks zero difference. In the reference row, adjusted for age, sex, and Swedish National Adult Reading Test score (NART-SWE), the average was 0.47 *SD* (95% confidence interval 0.11 to 0.84, *n* = 57). Each task interval crossed zero. The average combines information from all three tasks while accounting for the fact that the same people took them. Its shorter interval lies entirely above zero. The filled blue points show models without depression scores. The open gray points show the model that also includes the self-rated Montgomery–Åsberg Depression Rating Scale (MADRS-S). The wider intervals in this row indicate less precise estimates.

**Table 3.**
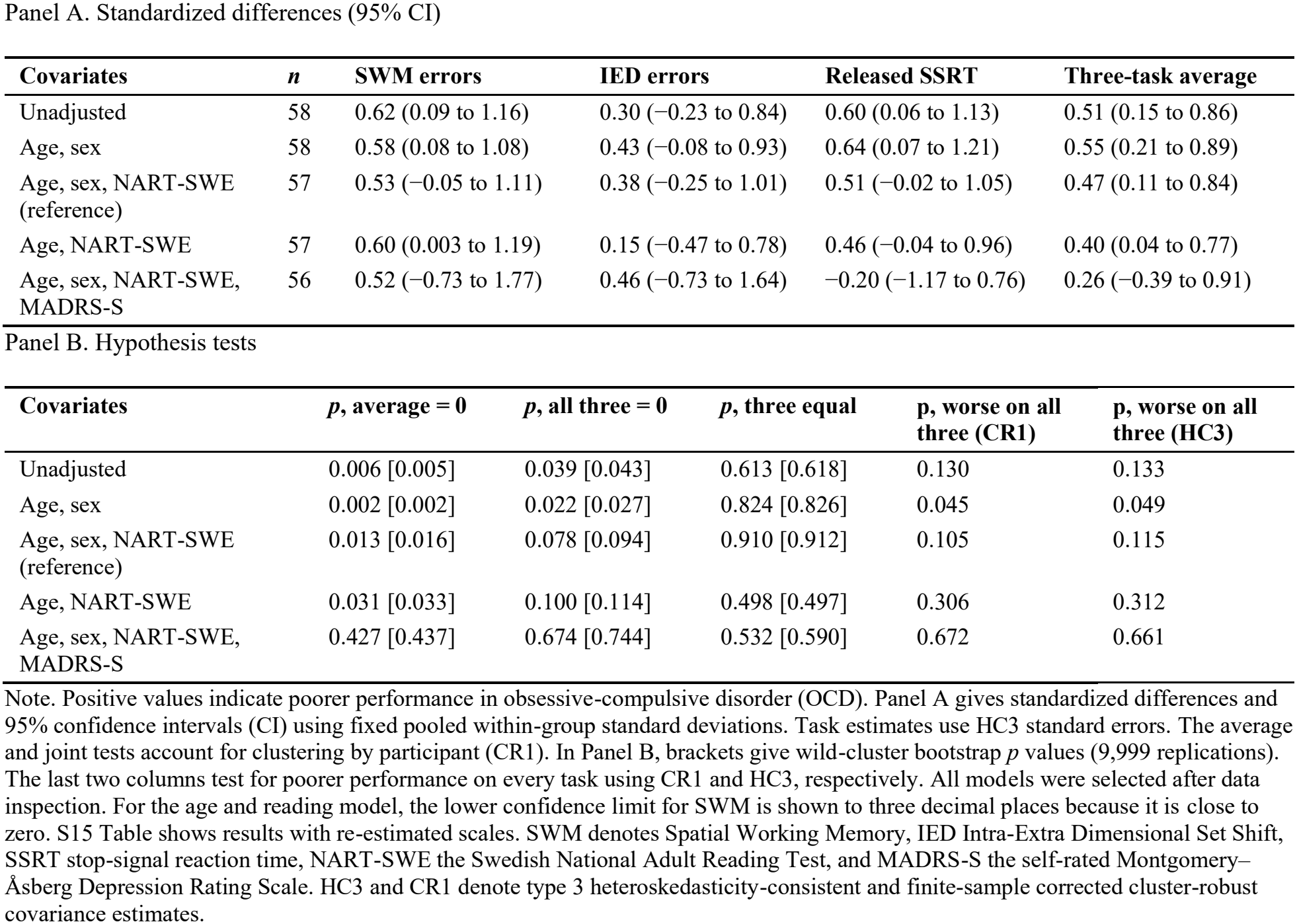
Individual task differences and their average across five models.

For the question of poorer performance on every task, the one-sided intersection-union test gave *p* = 0.115 with HC3 and *p* = 0.105 with CR1. In the model adjusting only for age and sex, the corresponding values were 0.049 and 0.045 (S16 Table). The reference model gave *F*(3, 56) = 2.39, *p* = 0.078 (bootstrap *p* = 0.094) for the joint test that all differences were zero and *F*(2, 56) = 0.09, *p* = 0.910 for equality across tasks. The 90% CI for the reference average extended from 0.17 to 0.78, beyond both illustrative ranges of ±0.30 and ±0.50 *SD* (Lakens, 2017).

Across the four models without MADRS-S, the average difference ranged from 0.40 to 0.55 *SD*. All four CIs excluded zero. The individual intervals excluded zero in three models for SWM, two for released SSRT, and none for IED. Omitting each control in turn gave averages of 0.44 to 0.52 *SD*, with lower confidence limits of 0.06 to 0.16. When the model also included BDD and used the SDs of all 84 records for scaling, the average was 0.45 (95% CI 0.10 to 0.80).

After multiple imputation, the three estimates were 0.56, 0.38, and 0.56 *SD*. The average was 0.50 (95% CI 0.13 to 0.87, *n* = 58). Adding depression gave a pooled average of 0.30 (−0.33 to 0.94, S16 Table). Using just SWM and released SSRT, the reference average was 0.52 (95% CI 0.11 to 0.93, *p* = 0.014, wild-cluster bootstrap *p* = 0.013). Its CI excluded zero in all four models without MADRS-S and included zero after we added MADRS-S (S14 Table).

The count models compared expected errors directly. In the reference model, the OCD group made an estimated 1.77 times as many SWM errors as controls (95% CI 1.08 to 2.90) and 1.76 times as many IED errors (1.01 to 3.07). S2 to S5 Tables and S2 Fig give the full results.

When we recalculated the scale in each bootstrap sample, the reference estimate of 0.47 *SD* had a percentile 95% CI of 0.12 to 0.84. All 10,000 resamples per model were valid. With the same procedure, the average was 0.45 (0.05 to 0.84) after omitting SWM, 0.52 (0.14 to 0.93) after omitting IED, and 0.46 (0.02 to 0.93) after omitting released SSRT (S15 Table).

### Depressive symptoms and medication

To separate the change in participants from the change in adjustment, we fitted both models to the same 56 people. The average difference was 0.46 *SD* (95% CI 0.09 to 0.84) before adding MADRS-S and 0.26 *SD* (−0.39 to 0.91) after adding it (S15 Table). The two estimates differ even though the participants are the same. Across the reference and depression-adjusted models, the variance inflation factor for group membership rose from 1.3 to 4.0, and task-specific standard errors increased by a factor of 1.8 to 2.2.

The differences after adjustment for depression were 0.52 *SD* for SWM (95% CI −0.73 to 1.77), 0.46 for IED (−0.73 to 1.64), and −0.20 for released SSRT (−1.17 to 0.76). In a complete-case reconstruction of the preprint’s three-group model, the corresponding differences were 0.46, 0.29, and −0.14 (*n* = 80, all *p* ≥ 0.32, S6 Table).

Among the six participants with OCD who did not take an SSRI, the reference differences from controls were 0.13 *SD* for SWM, 1.34 for IED, and 0.70 for released SSRT. For the 23 taking an SSRI, the respective differences were 0.64, 0.10, and 0.42. S7 Table gives all six estimates with their 95% CIs.

### How stage completion and stopping time relate to the recorded scores

Seven of 29 participants with OCD, 5 of 26 with BDD, and 3 of 29 controls did not pass stage 8 (Table 4), matching the counts in the preprint (Chen et al., 2021). The odds ratio for not passing was 2.71 for OCD versus controls (exact 95% CI 0.54 to 18.19, Fisher *p* = 0.297).

**Table 4.** Stage completion and set-shifting errors in Cohort 1.

|  |  | **Stages completed, *n*** |  |  | **Extra-dimensional errors, mean (SD)** |  |  |
| Group | *n* | 7 | 8 | 9 | All participants | Passed the shift stage | Did not pass the stage |
|---|---|---|---|---|---|---|---|
| Controls | 29 | 3 | 1 | 25 | 8.2 (9.3) | 5.9 (6.5) [*n* = 26] | 28.7 (0.6) [*n* = 3] |
| OCD | 29 | 7 | 4 | 18 | 11.3 (11.2) | 5.7 (5.0) [*n* = 22] | 29.1 (3.6) [*n* = 7] |
| BDD | 26 | 5 | 1 | 20 | 11.0 (10.7) | 7.0 (7.3) [*n* = 21] | 27.8 (4.2) [*n* = 5] |

Note. Values show the mean (*SD*) number of errors at the extra-dimensional shift. Brackets give participant counts. Seven completed stages indicate that the participant did not pass stage 8. OCD denotes obsessive-compulsive disorder, BDD body dysmorphic disorder, IED Intra-Extra Dimensional Set Shift, and *SD* standard deviation.

The 15 participants who did not pass made 22 to 34 errors at this stage, with a mean of 28.6. The 69 who passed averaged 6.2 errors (Figure 3). Of these, the 63 who completed all nine stages averaged 5.6 errors, and the six who finished stage 8 only averaged 12.0 (S16 Table). Among those who passed stage 8, the OCD and control groups averaged 5.7 and 5.9 errors, respectively (*g* = −0.03, 95% CI −0.59 to 0.52).

**Figure 3.**
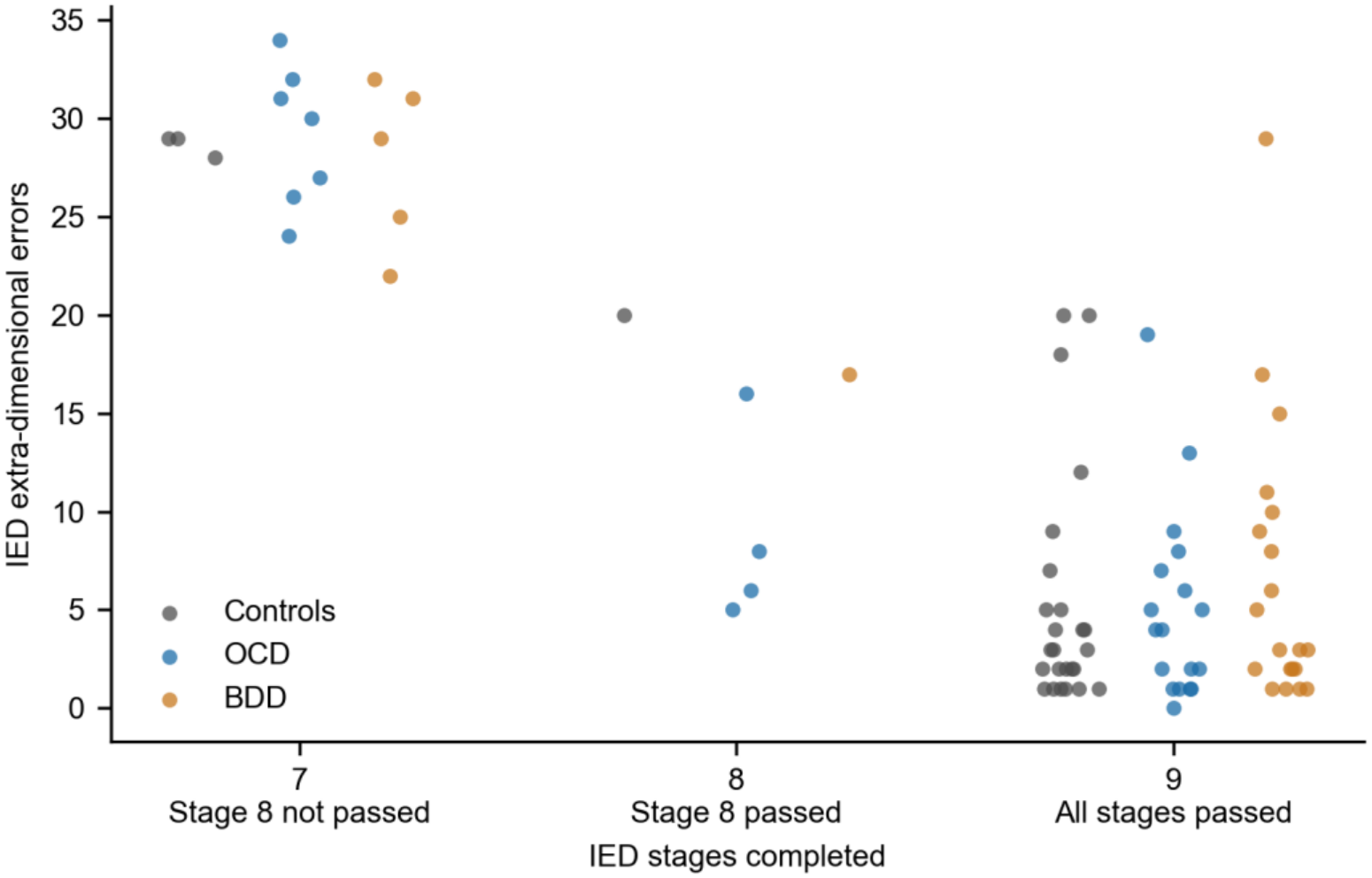
How did set-shifting errors vary with stage completion? Each dot shows one person in Cohort 1. The horizontal axis groups participants by the last stage they completed on the Intra-Extra Dimensional Set Shift (IED) task. The vertical axis counts errors at stage 8, when the relevant stimulus feature changes. Gray denotes controls, blue obsessive-compulsive disorder (OCD), and orange body dysmorphic disorder (BDD). Horizontal spacing separates points within each category. Those who completed seven stages reached stage 8 but did not pass it (15 people, mean 28.6 errors). The other 69 passed stage 8 and averaged 6.2 errors. Of those 69, six completed eight stages and 63 completed all nine. The separation between these groups shows why stage completion matters when interpreting the mean error count.

Two participants with OCD had stop-signal delays below 50 ms. One had a delay of 2 ms and the highest released SSRT (371 ms). Omitting these two observations reduced the mean SSRT difference from 26.6 to 16.4 ms (*g* = 0.45, 95% CI −0.07 to 0.98). The mean delay was 189 ms in OCD and 260 ms in controls.

In 27 of 29 OCD records, go-trial reaction time equaled the sum of released SSRT and delay. In all 55 control and BDD records, the values differed. Go-trial reaction time exceeded the sum by an average of 23.0 ms in controls and 24.5 ms in BDD (S8 Table and S3 Fig). Comparing OCD with controls gave a difference of −65.6 ms for go-trial reaction time (*g* = −0.67, 95% CI −1.20 to −0.15) and −44.3 ms for the arithmetic sum (*g* = −0.44, −0.96 to 0.07).

### BDD contrasts, further outcomes, and symptom severity

The unadjusted differences between participants with BDD and controls were *g* = 0.48 for SWM (95% CI −0.05 to 1.01), 0.27 for IED, and 0.27 for released SSRT (Table 2). The adjusted average was 0.30 *SD* (95% CI −0.01 to 0.62, *p* = 0.060). For OCD versus BDD, Hedges’ *g* was 0.17 for SWM, 0.03 for IED, and 0.36 for released SSRT. All three unadjusted CIs included zero (Table 2). S2 Table gives the adjusted comparisons.

Of the four additional outcomes, only go-trial reaction time differed between OCD and controls at *q* < 0.05 (S9 Table). Spearman correlations between symptom severity and performance ranged from 0.09 to 0.29 in OCD and from 0.04 to 0.29 in BDD (S10 Table).

### Second cohort and precision

In Cohort 2, the group with OCD made an average of 2.1 more SWM errors than healthy volunteers (31 versus 28 participants, *g* = 0.23, 95% CI −0.28 to 0.73) and 2.9 more IED errors (31 versus 29 participants, *g* = 0.33, 95% CI −0.17 to 0.84). Both estimates pointed in the same direction as in Cohort 1 (Table 2). The unadjusted SWM estimates differed by 0.39 between cohorts (*p* = 0.294, S11 Table).

After adjustment for age, sex, and verbal IQ, the SWM difference was 0.34 *SD* (95% CI −0.18 to 0.85, *n* = 58), and the IED difference was 0.41 *SD* (−0.13 to 0.95, *n* = 59). The shared MADRS range of 0 to 17 included 27 of 32 participants with OCD and all 30 volunteers. Adding MADRS gave differences of 0.26 (−0.33 to 0.86, *n* = 58) and 0.45 (−0.26 to 1.16, *n* = 59), respectively (S16 Table). Alternative rules for combining repeated records gave similar estimates (S13 Table).

With 29 people per group, the unadjusted comparison in Cohort 1 had 80% power to detect a difference of 0.75 *SD* and 46% power for a difference of 0.50 *SD*. For SWM in Cohort 2 the corresponding values were 0.74 *SD* and 47% (S12 Table).

## Discussion

### What the average adds to the individual task results

In the first cohort, adults with OCD performed more poorly than controls by an average of 0.47 *SD* across three executive tasks after adjustment for age, sex, and reading score. The three estimates lay close together, between 0.38 and 0.53 *SD*. Each task interval included zero, yet the interval for the average lay above zero (0.11 to 0.84). The way the tasks contribute information explains this apparent discrepancy. The same people took all three tests, but their scores did not move in perfect step. Averaging the three estimates reduced some of the sampling variation while the model accounted for the correlations within each person.

In the reference model, the clearest evidence concerns the average. To infer poorer performance on every task, each separate comparison must support that conclusion. With age and sex alone, both one-sided tests of poorer performance on every task gave *p* values just below 0.05. In the reference model, which added reading score and included one fewer control, both *p* values exceeded 0.10. The joint test allows a difference on any combination of tasks, including differences in opposite directions, and uses three degrees of freedom. The average tests one specific combination. The equality test asks whether the sizes differ across tasks. Its high *p* value means that these data provide little evidence of a difference in size across tasks. It does not show that the three differences are equal.

The comparison of the same 56 people helps explain why adjustment for depression matters. The estimate fell from 0.46 to 0.26 *SD*, and the interval widened markedly. Holding the sample fixed rules out a change in membership as the explanation for that shift. The groups shared a narrow band of depression scores. Only 3 of 28 participants with OCD scored within the control range, so much of the comparison at equal symptom levels rested on the assumption of a common linear relationship between symptom severity and performance in the two groups (Miller & Chapman, 2001; Westreich & Cole, 2010). Reading scores offer a useful contrast. The groups differed by about 0.8 *SD* in their means, yet most people in each group scored within the shared range. Looking at distributions tells us something that comparing means alone misses.

### How these estimates compare with earlier studies

The unadjusted differences in SWM and released SSRT (0.61 and 0.59) were close to the values of 0.47 and 0.62 in a task-level meta-analysis (Snyder et al., 2015). The IED estimate of 0.30 had a CI that included the corresponding meta-analytic estimate of 0.50 (S6 Fig). The difference of about 27 ms in released SSRT was also close to the 23 ms reported in a separate meta-analysis (Mar et al., 2022). An earlier PLOS ONE study found a standardized SSRT difference of 0.40 and no statistically significant go-trial difference (Sohn et al., 2014).

The larger synthesis of compulsivity and impulsivity tasks found no clear variation in effect sizes with study-level depression severity (Clarke et al., 2024). That finding addresses variation across studies. Our analysis examines the people within each study and asks how many actually shared a similar level of symptoms. These two approaches can yield different insights even when they use the same depression scale.

The original study by Chen and colleagues (Chen et al., 2023) and this reanalysis draw on largely the same observations. Their preprint describes a model that included depressive symptoms (Chen et al., 2021). We estimated an average across tasks before adding those symptoms, kept all released controls, and compared complete-case results with multiple imputation. These choices help explain why conclusions drawn from separate tests can differ from those drawn from an average.

Another CANTAB study reported point estimates in the opposite direction (Ren et al., 2021). Participants with OCD had a mean SSRT of 238 ms compared with 270 ms in controls. They also made fewer SWM total errors (8.5 versus 11.3) and fewer IED stage-8 errors (9.3 versus 12.4). The comparison highlights the value of reporting the task definition and the actual scores alongside the statistical test.

### What the second cohort and clinical comparisons add

The two cohorts show why symptom overlap and precision deserve separate attention. In Cohort 2 most participants with OCD scored within the volunteers’ depression range. Their verbal IQ estimates were also similar. In that cohort, more people had similar depression scores across groups, yet the intervals for both tasks remained wide. The two cohorts used different depression measures. The working-memory estimate was smaller than in Cohort 1, while the two set-shifting estimates were similar. Repeating the analysis with different rules for the four records per person changed these estimates little.

The BDD comparison shifts the focus from differences between patients and controls to differences between clinical groups. The average for BDD relative to controls lay between zero and the corresponding estimate for OCD. The intervals for the direct comparisons of OCD with BDD included zero and allowed a range of differences. Within each clinical group, task scores were only modestly related to symptom ratings. Taken together, these findings make it useful to distinguish the performance of a group from the variation in symptom severity among its members.

### What an error or a stopping time means

Set shifting illustrates how scoring can shape a group difference. Participants who did not pass stage 8 averaged 28.6 errors. Those who passed averaged 6.2. A group mean reflects both how many people pass the stage and how many errors people make within each of the two categories. In this sample, the groups differed more visibly in the number who did not pass than in the average errors among those who passed. Including all 69 people who passed stage 8 matters here. The six who stopped after that stage made about twice as many errors as those who finished the task. An earlier study of BDD also found substantial difficulty completing this stage (Jefferies-Sewell et al., 2017).

The count models put the difference in familiar terms. The estimated number of errors was about three-quarters higher in OCD for both tasks. Both ratio intervals excluded one, while the task-specific reference intervals in *SD* units included zero. The models differ in scale, assumptions about the distribution of errors, and the way they estimate uncertainty (HC0 versus HC3). A reader interested in the expected number of errors can use the ratios. A reader comparing performance across tasks needs the common scale.

The stop-signal task raises a different question. A recorded stopping time depends on how responses and delays enter the calculation (Verbruggen et al., 2019). The close arithmetic agreement among the three summaries in most OCD records, alongside a different pattern in both other groups, gives investigators a specific feature to check against trial files. The raw SSRT difference fell from 26.6 to 16.4 ms when we omitted the two participants with unusually short delays. This shows how much those records contribute to the comparison. The average across working memory and set shifting remained positive when we left stopping time out altogether.

### Implications for psychological assessment

For a psychologist reading a cognitive assessment study, the distinction matters most when choosing how to describe a difficulty. Consider a report that a group made more set-shifting errors. Asking how many people reached the next stage separates difficulty learning the new rule within the allotted trials from the number of errors made by those who eventually learned it. The two descriptions suggest different questions for a follow-up assessment. One concerns whether a person can adopt a new rule. The other concerns how much feedback the person needs to do so.

The same reasoning applies to outcomes beyond the laboratory. A treatment-trial analysis found no clear relationship between its measures of cognitive flexibility and treatment outcomes (van Passel et al., 2025). A useful next test would ask whether stage completion or the pattern of errors predicts a defined daily difficulty, such as resuming an activity after an interruption, after accounting for baseline symptoms. This would connect a specific aspect of performance to a question patients and clinicians can recognize.

### Strengths and limitations

Our contribution is to show why the evidence for an average difference can be clearer than the evidence for each task in the same study. By fitting two models to the same 56 people, we also separated the change in adjustment for depressive symptoms from the change in sample size. Omitting each control in turn, imputing missing covariates, and re-estimating the standard deviations each gave a similar average. Each pair of tasks also gave a positive estimate. The three-group model retained the direction of the difference under a broader scaling rule. S1 File makes the code and aggregate outputs available so that readers can examine each decision.

The analyses were exploratory. We selected the questions and models after reading the published findings and examining the data. The intervals reflect sampling variation within each analysis and omit uncertainty from that selection. We adjusted for multiple comparisons within specified sets of tasks. These adjustments do not cover every exploratory analysis. The checks use overlapping records, and the samples provide limited precision for individual tasks. Equal weighting summarizes these three group differences. It does not validate a single executive-function score. Task reliability can further constrain interpretation of differences between individuals (Hedge et al., 2018). Our analyses did not evaluate diagnostic accuracy, everyday functioning, or treatment response. Clinical use and generalization to individual patients therefore remain untested. The distributions in S6 Fig are hypothetical.

The cross-sectional design cannot establish whether depressive symptoms preceded OCD, followed it, or shared causes with it (Schisterman et al., 2009). A smaller adjusted estimate does not show that depression explains the difference. NART-SWE was measured at the same assessment and its role in the causal sequence is uncertain. Overlap on each variable separately does not guarantee overlap on all of them together (S16 Table). Only six participants with OCD in Cohort 1 were recorded as taking no SSRI. We cannot separate any effect of SSRI use from treatment selection and illness characteristics in these subgroups.

Several features of the source records affect interpretation. We could not identify which of the 29 control records accounted for the difference from the 28 reported or verify the interpretation of the sex code. We did not have the full text of the final article or the original analysis code to check its methods. Our reconstruction used the preprint and complete cases. It did not reproduce the bagged-tree imputation described in the preprint. Selecting participants who passed stage 8 conditions on performance itself, so similar means in that subset do not establish intact shifting ability. Without stop-signal trials, we could not verify the SSRT estimator or response probabilities. The arithmetic pattern alone cannot establish a scoring error, and the post hoc 50-ms cutoff served only as an influence check.

Cohort 2 differed in recruitment, age, and covariates. It supplied two of the three tasks and a different depression measure. It therefore provides context for those tasks without independently replicating the three-task average. We could not map the four release rows per person to the two image-verification blocks in the original article or determine which conflicting IQ and MADRS entries were correct. The alternative coding rules quantify the influence of those choices.

### Designing the next study

A prospective study could specify the comparison before recruitment and recruit patients and controls across overlapping ranges of depressive symptoms. Recording stage transitions and stop-signal trials would allow researchers to check how each score arose. With about 30 people per group, the simple two-group comparisons here had less than even odds of detecting a difference of 0.50 *SD*. A new study should plan sample size for its actual target, whether an average or a difference on every task. A claim of equivalence would require an independently justified margin (Lakens, 2017). Validation for patients would also require reliable individual scores and measured outcomes in a new sample (Hedge et al., 2018).

## Conclusions

Adults with OCD in the first cohort performed more poorly than controls by an average of 0.47 *SD* across three executive tasks. The average stayed positive when each task was omitted in turn. Examining the same people before and after adjustment for depression showed how the choice of comparison changed the estimate. Reporting stage completion alongside errors also showed how errors were distributed among people who passed the rule change and those who did not. Together, these comparisons give psychologists a way to interpret an overall group difference while keeping the evidence for each ability in view.

## Consent for publication

Not applicable. This article contains no identifying participant information.

## Data availability

The Cohort 1 data are available from Mendeley Data under CC BY 4.0 (Chen, 2018). The Cohort 2 file, SCZ_OCS_study.csv, is third-party data in the public GitHub repository of Biria and colleagues, pinned to commit 60845827a104d7a386fa7915a2fe656583e5eaf7 (Biria, *n*.d.). The repository has no license, so neither the file nor a participant-level derivative is redistributed here. The original authors gave written permission for this use. Other researchers can obtain the file from the same public source; we had no special access privileges. Questions about reuse should be directed to the source authors. S1 File contains analysis code, a licensed Cohort 1 derivative, a Cohort 2 retrieval and hash-check script, and aggregate result files.

## Author contributions

Alireza Sedghi: conceptualization, methodology, validation, formal analysis, data curation, visualization, writing—original draft, and writing—review and editing. Hojjatollah Farahani: writing—original draft and writing—review and editing.

## Acknowledgments

We thank Chen and colleagues and Biria and colleagues for sharing their study data.

## Use of artificial intelligence

The authors used Muse (Meta) for code review and text editing and ChatGPT (OpenAI) to assist with drafting, analysis code, scientific review, and figure preparation. They used Harness² and Academic Writing Toolkit for additional checks, AI Humanizer and ShadowGPT for selected passages, and Research Humanizer and Humanize Writing for editorial review. The analyses ran locally. Proposed edits were checked against the sources and numerical results. The authors take responsibility for the manuscript.

## Supporting information captions

S1 Appendix. Statistical procedures and details for reproducing the analysis. (DOCX)

S1 Table. Missing values, overlap in depression scores, and variance inflation in Cohort 1. (DOCX)

S2 Table. Group differences by task and covariate set. (DOCX)

S3 Table. Group differences after multiple imputation of missing covariates. (DOCX)

S4 Table. Changes in the estimates after omitting controls, including BDD, or changing the scale. (DOCX)

S5 Table. Ratios of expected working-memory and set-shifting error counts. (DOCX)

S6 Table. Complete-case reconstruction of the three-group model in the Chen preprint (Chen et al., 2021). (DOCX)

S7 Table. Task performance by SSRI use compared with controls. (DOCX)

S8 Table. Stage completion and relationships among stop-signal measures in Cohort 1. (DOCX)

S9 Table. Group differences on four additional task outcomes. (DOCX)

S10 Table. Correlations between symptom severity and task scores. (DOCX)

S11 Table. Cohort 2 task estimates and the corresponding comparisons in Cohort 1. (DOCX)

S12 Table. Precision of the unadjusted group comparisons. (DOCX)

S13 Table. How the choice of one record per participant affects the Cohort 2 estimates. (DOCX)

S14 Table. Average differences based on working memory and stopping time. (DOCX)

S15 Table. Checks on symptom overlap, scaling, and estimates in the same participants. (DOCX)

S16 Table. Covariate overlap, imputation, Cohort 2 models, tests across tasks, and stage completion. (DOCX)

**S1 Fig. Distributions of the three task scores in Cohort 1.** From left to right, the panels show returns to previously successful boxes in Spatial Working Memory (SWM), errors when switching to a new stimulus dimension in the Intra-Extra Dimensional Set Shift (IED), and released stop-signal reaction time (SSRT) in milliseconds. Each dot is one participant. Gray indicates controls (29), blue obsessive-compulsive disorder (OCD, 29), and orange body dysmorphic disorder (BDD, 26). Dots are spread horizontally for visibility. Short black lines mark the group means. Higher scores indicate poorer performance. The OCD group has a higher mean than the controls on all three tasks, yet individual scores overlap in each panel. Each vertical axis uses the original units of that test. (TIF)

**S2 Fig. Does the average depend on a particular control record?** Each panel shows 29 analyses of Cohort 1, each omitting a different control. Points show the difference between obsessive-compulsive disorder (OCD) and controls after adjustment for age, sex, and reading score. Values above zero indicate poorer performance in OCD. The units are pooled within-group standard deviations (*SD*). Vertical lines give 95% confidence intervals, and the dotted line marks zero. Each panel orders the estimates separately from smallest to largest, so the same horizontal position can represent different omitted controls. The first three panels show Spatial Working Memory (SWM) errors, Intra-Extra Dimensional Set Shift (IED) errors, and released stop-signal reaction time (SSRT). The average in the last panel ranges from 0.44 to 0.52 *SD*. Its interval stays above zero whichever control is omitted. (TIF)

**S3 Fig. How closely do the three recorded stopping measures agree?** The horizontal axis adds released stop-signal reaction time (SSRT) to stop-signal delay. The vertical axis shows the recorded reaction time on go trials. Both axes use milliseconds. Circles indicate controls, squares obsessive-compulsive disorder (OCD), and triangles body dysmorphic disorder (BDD). Each symbol represents one Cohort 1 participant. Points on the dotted diagonal have equal values on both axes. Above the diagonal, go-trial reaction time exceeds the sum. The two values agreed in 27 of 29 OCD records and in none of the 55 control and BDD records. Some symbols coincide because several records have similar values. The pattern shows why it is important to check how each group’s times were calculated. (TIF)

**S4 Fig. How the three task scores answer four questions.** Read the top row from left to right. We put each score on a common scale using its pooled within-group standard deviation (*SD*), fitted five models, and averaged the three differences with equal weights. The shaded box below the top row identifies the reference question about average performance. The other boxes distinguish three questions. Is there evidence of any difference? Do its sizes vary across tasks? Is performance poorer in obsessive-compulsive disorder (OCD) on every task? The last row shows which checks address covariate overlap, scoring, and the influence of a single observation or task. (TIF)

**S5 Fig. How many people contributed to each comparison?** Follow the two columns from top to bottom. In Cohort 1, the 84 records included 29 people with obsessive-compulsive disorder (OCD), 29 controls, and 26 with body dysmorphic disorder (BDD). The main comparison used 58 people before adjustment, 57 with a reading score, and 56 with both reading and depression scores. In Cohort 2, each person contributed four rows. We combined numeric values by their median and retained consistent group and sex labels. Of the 62 people in the selected groups, 59 had working-memory scores and 60 had set-shifting scores. Adjusting for age, sex, and verbal IQ yielded 58 and 59 observations, respectively. Only working memory and set shifting could be compared across both cohorts. (TIF)

**S6 Fig. How large is a difference of 0.47 standard deviations?** Panel A compares people with obsessive-compulsive disorder (OCD) and controls. Filled circles and open squares show unadjusted Hedges’ *g* in Cohorts 1 and 2, respectively. The dotted line marks zero difference. Lines show 95% confidence intervals. Positive values indicate more errors or longer released stop-signal reaction time (SSRT) in OCD. Open diamonds mark task estimates from a meta-analysis (Snyder et al., 2015) for comparison. Only Cohort 1 supplied SSRT. The filled diamond in the bottom row shows the average of three standardized differences after adjustment for age, sex, and reading score. Panel B illustrates two hypothetical normal distributions with equal variance and means 0.47 standard deviations (*SD*) apart. The blue curve represents controls and the green curve represents OCD. The horizontal axis shows hypothetical scores. The height of each curve shows where scores are most concentrated. Their overlap illustrates how people from either group can have similar scores. In this example, a randomly chosen control would outperform a randomly chosen patient about 63% of the time. This value comes from the hypothetical curves. (TIF)

S1 Checklist. Locations of the STROBE reporting items. (DOCX)

S1 File. Analysis code, figure scripts, a licensed Cohort 1 data file, instructions for obtaining Cohort 2, and aggregate results. (ZIP)

